# Changing patterns of HIV testing gaps and HIV-positive never-tested populations in Zambia, 2007–2024

**DOI:** 10.64898/2026.12.03.26369614

**Authors:** Chibuzor Precious Emmanuel, Egbeadumah Emmanuel

**Affiliations:** Department of Medical Microbiology and Infectious Diseases, University of Manitoba, Winnipeg, Canada; School of Public Health, University of Alberta, Edmonton, Alberta, Canada

**Keywords:** HIV testing, Never-testing, Zambia, Demographic and Health Surveys, Age–sex disparities, Population-based surveys

## Abstract

**Objectives:** To describe national and age–sex-specific patterns in lifetime never-testing and HIV-positive never-testing in Zambia, and changes in the composition of these populations.

**Study design:** Repeated cross-sectional analysis of four Zambia Demographic and Health Surveys conducted between 2007 and 2024.

**Methods:** We analysed adults aged 15–49 years accounting for survey weights, clustering and stratification. Never-testing estimates used eligible interview samples; HIV-positive never-testing estimates required linked definitive HIV results. We estimated prevalence, age–sex population shares and within-group changes between 2018 and 2024, using Holm-adjusted tests. Sensitivity analyses examined standardisation, HIV classification, denominators and survey strata.

**Results:** Never-testing declined between 2007 and 2018 but subsequently increased from 13.1% to 15.5% among women and from 22.4% to 27.7% among men by 2024. Among women and men aged 15–24 years, increases were 8.50 percentage points (95% confidence interval 6.23–10.77) and 13.23 (10.33–16.13), respectively; estimates declined among older adults. The joint prevalence of HIV-positive never-testing decreased from 81.81 per 1,000 in 2007 to 4.92 in 2024, although laboratory differences limit historical comparability. Younger adults accounted for 85.1% of never-tested respondents in the 2024 HIV-linked sample; younger men constituted the largest share of HIV-positive never-tested respondents (39.2%). Age standardisation preserved the recent national increases in never-testing.

**Conclusions:** Increasing never-testing among younger adults coincided with lower HIV-positive never-testing estimates. These outcomes warrant separate monitoring to inform differentiated testing strategies that address younger adults’ needs while maintaining access for older adults and strengthening linkage to prevention and treatment.

## Introduction

HIV testing provides an entry point to prevention, treatment, and care. WHO recommends differentiated services, including self-testing and network-based approaches, to reach underserved populations [1]. Despite progress, UNAIDS estimates indicate a continuing gap in knowledge of HIV status [2]. Across sub-Saharan Africa, increasing diagnosis coverage has been accompanied by declining test positivity and fewer first-time diagnoses among positive tests [3]. Identifying populations with remaining testing gaps is therefore essential for directing services.

Zambia’s 2024 Demographic and Health Survey (ZDHS) estimated HIV prevalence at 8.7% among adults aged 15–49 years [4]. National assessments documented improvements in viral suppression between 2016 and 2021, although suppression remained lower among young people [5]. Earlier ZDHS analyses identified increasing recent testing among youth between 2007 and 2018, alongside demographic and socioeconomic inequalities [6]. Among sexually active, unmarried young men in 2018, never-testing was associated with younger age and socioeconomic disadvantage [7]. These differences have implications for service delivery: a Zambian trial found that adding self-testing to door-to-door services improved knowledge of HIV status, particularly among men [8].

Lifetime testing coverage and HIV-positive never-testing capture distinct aspects of testing gaps. The latter identifies respondents with HIV who report no previous testing, but does not capture all undiagnosed infections: previously tested individuals may subsequently acquire HIV, and testing histories may be misreported [9]. Moreover, the age–sex groups accounting for the largest shares of never-tested adults may differ from those accounting for the largest shares of HIV-positive never-tested adults. Examining these outcomes together can reveal patterns obscured by national testing estimates alone.

We analysed four ZDHS waves spanning 2007–2024 to describe national and age–sex-specific patterns in never-testing and the joint prevalence of HIV positivity and never-testing among adults aged 15–49 years. We examined the age–sex composition of both populations and estimated within-group changes between 2018 and 2024. Distinguishing lifetime testing coverage, the joint outcome and population composition provides complementary evidence to inform differentiated HIV testing strategies in Zambia.

## Methods

### Study design and population

We analysed the 2007, 2013–2014, 2018 and 2024 Zambia Demographic and Health Surveys (ZDHS). Each used stratified, two-stage cluster sampling, selecting enumeration areas with probability proportional to size within province–urban/rural strata, followed by households from updated listings [10–13]. Following DHS authorisation, we obtained individual interview, household-member and HIV biomarker files and linked records using cluster, household and member identifiers. Surveys contributed independent cross-sectional samples.

Eligible respondents were women and men aged 15–49 years who completed an interview, linked to a household-member record, and stayed in the household the preceding night. Never-testing analyses included respondents with known testing histories, regardless of biomarker availability. HIV-linked analyses additionally required definitive HIV results and usable HIV weights. Exclusions were applied sequentially for nondefinitive HIV results, unknown testing history, and unusable HIV weights, assigning each excluded respondent to one category (Table 1).

**Table 1:**
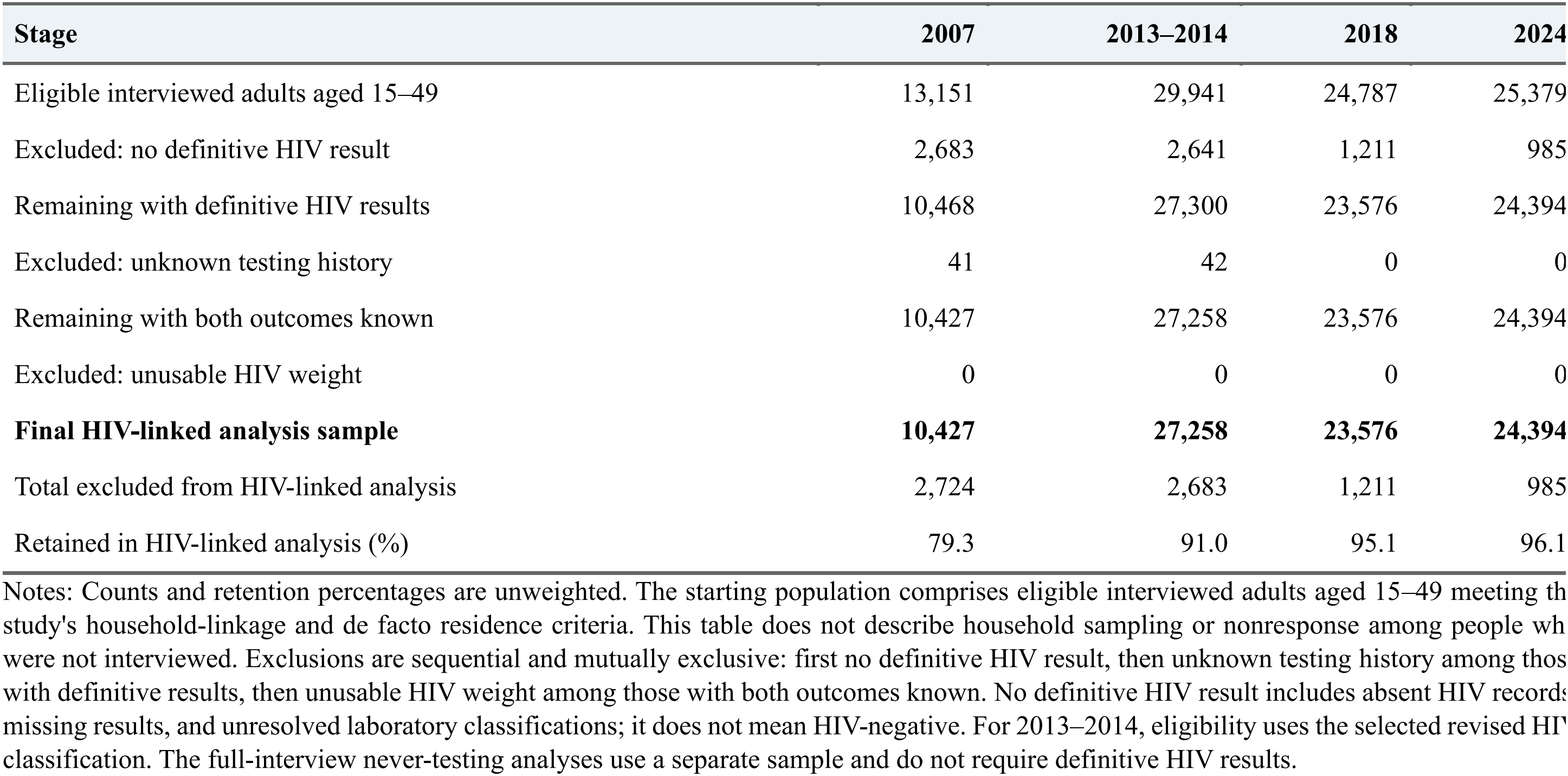
Participant flow into the HIV-linked analysis, Zambia, 2007–2024.

| **Stage** | **2007** | **2013–2014** | **2018** | **2024** |
|---|---|---|---|---|
| Eligible interviewed adults aged 15–49 | 13,151 | 29,941 | 24,787 | 25,379 |
| Excluded: no definitive HIV result | 2,683 | 2,641 | 1,211 | 985 |
| Remaining with definitive HIV results | 10,468 | 27,300 | 23,576 | 24,394 |
| Excluded: unknown testing history | 41 | 42 | 0 | 0 |
| Remaining with both outcomes known | 10,427 | 27,258 | 23,576 | 24,394 |
| Excluded: unusable HIV weight | 0 | 0 | 0 | 0 |
| **Final HIV-linked analysis sample** | **10,427** | **27,258** | **23,576** | **24,394** |
| Total excluded from HIV-linked analysis | 2,724 | 2,683 | 1,211 | 985 |
| Retained in HIV-linked analysis (%) | 79.3 | 91.0 | 95.1 | 96.1 |

Notes: Counts and retention percentages are unweighted. The starting population comprises eligible interviewed adults aged 15–49 meeting the study's household-linkage and de facto residence criteria. This table does not describe household sampling or nonresponse among people who were not interviewed. Exclusions are sequential and mutually exclusive: first no definitive HIV result, then unknown testing history among those with definitive results, then unusable HIV weight among those with both outcomes known. No definitive HIV result includes absent HIV records, missing results, and unresolved laboratory classifications; it does not mean HIV-negative. For 2013–2014, eligibility uses the selected revised HIV classification. The full-interview never-testing analyses use a separate sample and do not require definitive HIV results.

### Outcome definitions and population composition

Never-testing was defined by responses to v781 (women) or mv781 (men): 0 indicated never-tested and 1 ever-tested, irrespective of receipt of previous test results. Missing or unclassifiable responses were excluded. Estimates were expressed as percentages.

HIV status was classified using hiv03 (0 negative; 1, 2 or 3 positive), except in 2013–2014, when the principal analysis used revised shiv51 results (0 negative; 1 positive). Other categories and missing results were nondefinitive and were not classified as HIV-negative.

The joint outcome identified respondents with positive HIV results who reported never testing. Estimates were expressed per 1,000 eligible HIV-linked respondents; subgroup denominators included all respondents in the relevant group, regardless of HIV status. This outcome does not capture all undiagnosed HIV infections. Coding, denominators and weights are documented in Supplementary Table S12.

We estimated outcomes for women and men aged 15–24 and 25–49 years. Within the HIV-linked sample, we also estimated each group’s weighted share of all never-tested respondents and HIV-positive never-tested respondents. Shares summed to 100% within each population and wave. Within-wave differences between these shares described relative representation, rather than group-specific prevalence or temporal change. Standard errors incorporated covariance through contrasts of jointly estimated, survey-weighted quantities [14].

### Statistical analysis

Analyses characterised population patterns and within-group changes rather than independent covariate effects or causal relationships. Survey designs incorporated weights, primary sampling units and v022/mv022 strata, with survey-domain estimation for subpopulations [15]. Full-interview estimates used sex-specific interview weights; HIV-linked analyses used HIV weights.

We reported weighted estimates with pointwise 95% confidence intervals (CIs) and unweighted sample sizes and event counts. Unstandardised binary-outcome CIs were obtained using the logit method in svyciprop and then transformed back to the proportion scale [14].

Historical patterns were described using wave-specific estimates. Exploratory comparisons estimated 2024 minus 2018 changes within each age–sex group, expressed in percentage points for never-testing and per 1,000 for the joint outcome. Assuming independent waves, change variances were summed as wave-specific variances. CIs and two-sided tests used an approximate t distribution with Welch–Satterthwaite degrees of freedom derived from wave-specific variances and survey-design degrees of freedom [16]. Holm adjustment covered four comparisons separately within each outcome; CIs remained unadjusted for multiplicity. Tests assessed within-group changes, not differences in changes between groups.

Included and excluded HIV-linked respondents were compared by age, residence, education, wealth and testing history within each sex and wave, using interview-weighted percentages and unweighted counts without hypothesis tests (Supplementary Table S11). Analyses used R 4.4.1, with haven for importing data, survey for estimation and ggplot2 for figures.

### Standardisation and sensitivity analyses

We directly standardised HIV-linked estimates to the equally averaged survey-specific HIV-weighted age–sex distributions of the four linked samples, using 14 cells defined by sex and five-year age bands from 15–19 to 45–49 years. Sex-specific full-interview estimates used the corresponding reference cells normalised within sex.

Delta-method variances used jointly estimated survey-weighted cell membership and outcome quantities, accounting for survey design and covariance. Reference weights were treated as fixed, without propagating their uncertainty. We repeated standardisation using six cells defined by sex and ages 15–24, 25–34 and 35–49 years.

Sensitivity analyses compared original and revised 2013–2014 HIV classifications. DHS documentation describes additional INNO-Lia confirmatory testing and recommends including inconclusive results in HIV-prevalence denominators. We therefore evaluated expanded denominators retaining indeterminate or inconclusive results across waves while holding the observed HIV-positive never-tested numerator constant. This assessed denominator sensitivity without resolving unknown HIV status. We also examined the alternative v023 strata specification for 2024.

## Results

### Analytical samples

Eligible interviewed samples comprised 13,151, 29,941, 24,787 and 25,379 respondents in 2007, 2013–2014, 2018 and 2024, respectively. HIV-linked samples included 10,427, 27,258, 23,576 and 24,394 respondents, representing 79.3%, 91.0%, 95.1% and 96.1% of eligible respondents (Table 1). Most exclusions reflected unavailable definitive HIV results. Never-testing analyses used the larger interview samples with known testing histories. Characteristics of included and excluded respondents are reported in Supplementary Table S11.

### National patterns in HIV testing gaps

Estimated never-testing declined between 2007 and 2018 before increasing in 2024 (Figure 1A; Table 2). Among women, estimates were 60.4% (95% CI 58.5–62.3), 13.1% (12.2–14.1) and 15.5% (14.7–16.4), respectively. Corresponding estimates among men were 78.0% (76.6– 79.3), 22.4% (21.1–23.8) and 27.7% (26.7–28.7). Never-testing was consistently higher among men.

**Table 2:** National HIV testing results, Zambia, 2007–2024.

| **Outcome** | **Population** | **Wave** | **Sample N** | **Events n** | **Weighted estimate (95% CI)** | **Unit** |
|---|---|---|---|---|---|---|
| Never tested | Women | 2007 | 7,116 | 4,210 | 60.4 (58.5–62.3) | Percent |
| Never tested | Women | 2013–2014 | 16,365 | 3,190 | 19.6 (18.6–20.5) | Percent |
| Never tested | Women | 2018 | 13,683 | 1,894 | 13.1 (12.2–14.1) | Percent |
| Never tested | Women | 2024 | 13,951 | 2,167 | 15.5 (14.7–16.4) | Percent |
| Never tested | Men | 2007 | 5,973 | 4,597 | 78.0 (76.6–79.3) | Percent |
| Never tested | Men | 2013–2014 | 13,530 | 4,743 | 36.3 (35.1–37.5) | Percent |
| Never tested | Men | 2018 | 11,104 | 2,626 | 22.4 (21.1–23.8) | Percent |
| Never tested | Men | 2024 | 11,428 | 3,268 | 27.7 (26.7–28.7) | Percent |
| HIV-positive and never tested | All adults | 2007 | 10,427 | 841 | 81.81 (74.42–89.87) | Per 1,000 |
| HIV-positive and never tested | All adults | 2013–2014 | 27,258 | 357 | 14.09 (12.27–16.16) | Per 1,000 |
| HIV-positive and never tested | All adults | 2018 | 23,576 | 141 | 7.18 (5.71–9.02) | Per 1,000 |
| HIV-positive and never tested | All adults | 2024 | 24,394 | 114 | 4.92 (3.92–6.19) | Per 1,000 |

Notes: All participants are aged 15–49. Sample N and events n are unweighted counts. Estimates and pointwise 95% confidence intervals account for the survey design. Never-testing estimates use the full eligible interview sample with known testing histories and sex-specific interview weights. Joint HIV-positive never-testing estimates use the eligible linked sample with definitive HIV results, known testing histories, and HIV weights. The joint-outcome denominator is all eligible adults in that linked sample, not only HIV-positive or never-tested adults. Estimates are not age-standardised. Historical HIV comparisons are affected by laboratory-method differences; 2013–2014 uses the revised HIV classification.

**Figure 1.**
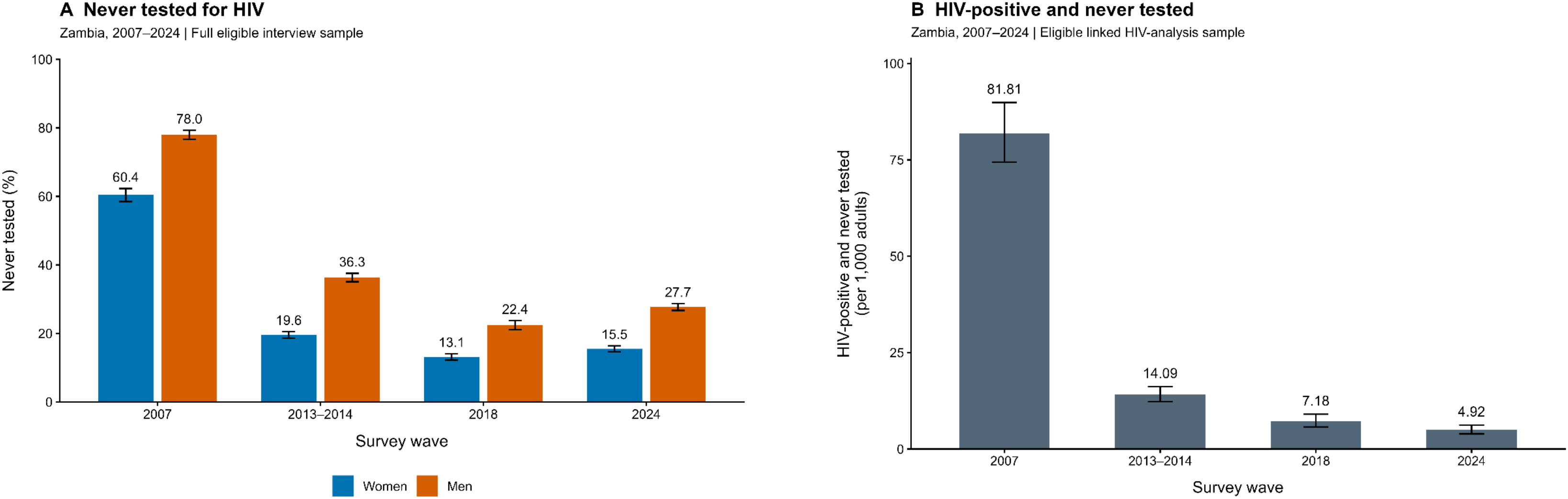
National patterns in HIV testing gaps among adults aged 15–49 years, Zambia, 2007–2024. (A) Self-reported never-testing among women and men, expressed as survey-weighted percentages. Estimates use the full eligible interview sample with known testing histories and sex-specific interview weights. (B) Joint prevalence of HIV positivity and self-reported never-testing, expressed per 1,000 adults in the eligible HIV-linked sample with definitive HIV results, known testing histories, and usable HIV weights. The denominator includes both HIV-positive and HIV-negative adults. Bars show weighted estimates; error bars show pointwise 95% confidence intervals accounting for the survey design. Estimates are not age-standardised. Historical HIV comparisons are affected by laboratory-method differences; 2013–2014 uses the revised HIV classification. HIV-positive never-testing is not equivalent to all undiagnosed HIV infections.

Joint HIV-positive never-tested estimates decreased across successive surveys: 81.81 per 1,000 (95% CI 74.42–89.87) in 2007, 14.09 (12.27–16.16) in 2013–2014, 7.18 (5.71–9.02) in 2018 and 4.92 (3.92–6.19) in 2024 (Figure 1B; Table 2). These descriptive comparisons are subject to differences in laboratory methods; 2013–2014 estimates used the revised HIV classification.

### Age- and sex-specific patterns and changes between 2018 and 2024

Never-testing was consistently higher among adults aged 15–24 than 25–49 years in both sexes (Figure 2A; Supplementary Table S1). Between 2018 and 2024, estimates increased from 24.0% to 32.5% among young women and from 38.5% to 51.7% among young men: changes of +8.50 percentage points (95% CI 6.23–10.77) and +13.23 (10.33–16.13), respectively. Among women and men aged 25–49 years, changes were −1.98 percentage points (−2.84 to −1.12) and −1.86 (−3.27 to −0.46). All four within-group changes remained statistically significant after Holm adjustment (Figure 3C; Supplementary Table S3).

**Figure 2.**
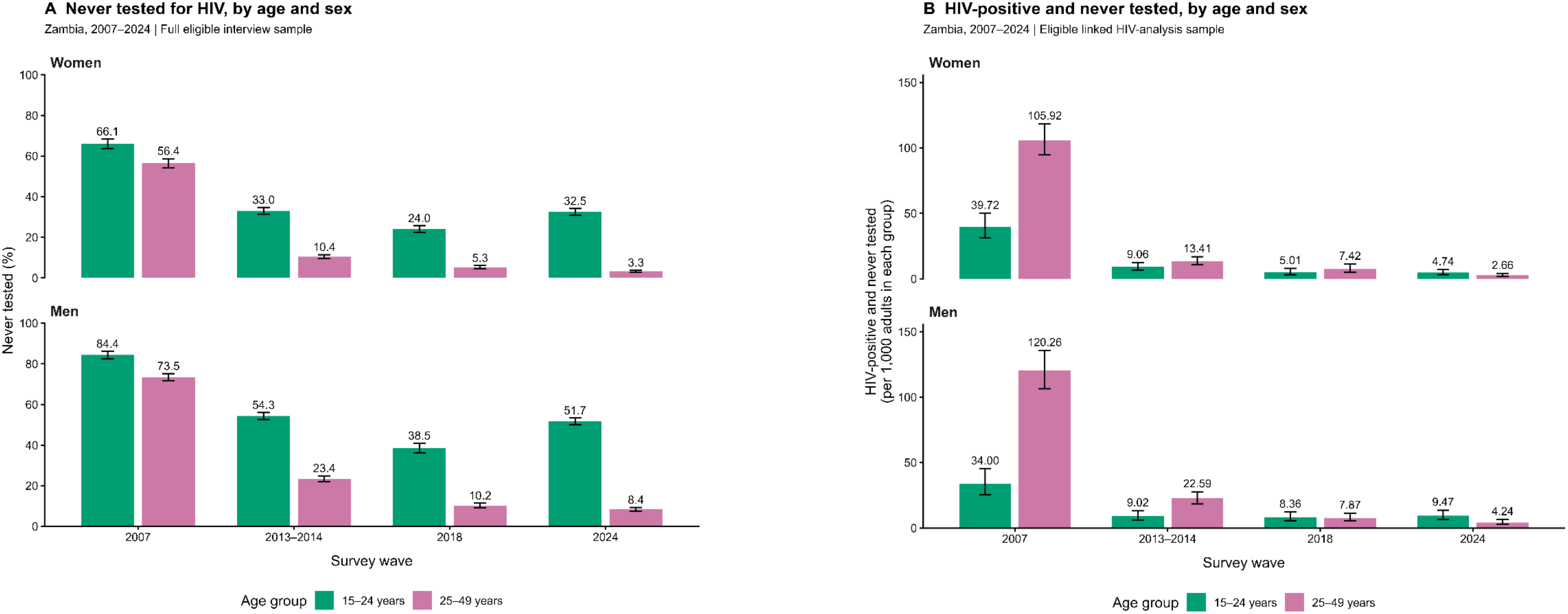
HIV testing gaps by age and sex, Zambia, 2007–2024. (A) Self-reported never-testing, expressed as survey-weighted percentages among eligible interviewed adults with known testing histories, using sex-specific interview weights. (B) Joint prevalence of HIV positivity and self-reported never-testing, expressed per 1,000 adults within each age–sex group in the eligible HIV-linked sample with definitive HIV results, known testing histories and usable HIV weights. Denominators include both HIV-positive and HIV-negative adults. Groups comprise women and men aged 15–24 and 25–49 years. Bars show weighted estimates; error bars show pointwise 95% confidence intervals accounting for survey clustering and stratification. Estimates are not age-standardised within groups. Confidence-interval overlap alone does not establish differences between groups or waves. Historical HIV comparisons are affected by laboratory-method differences; 2013–2014 uses the revised HIV classification. HIV-positive never-testing is not equivalent to all undiagnosed HIV infections.

**Figure 3.**
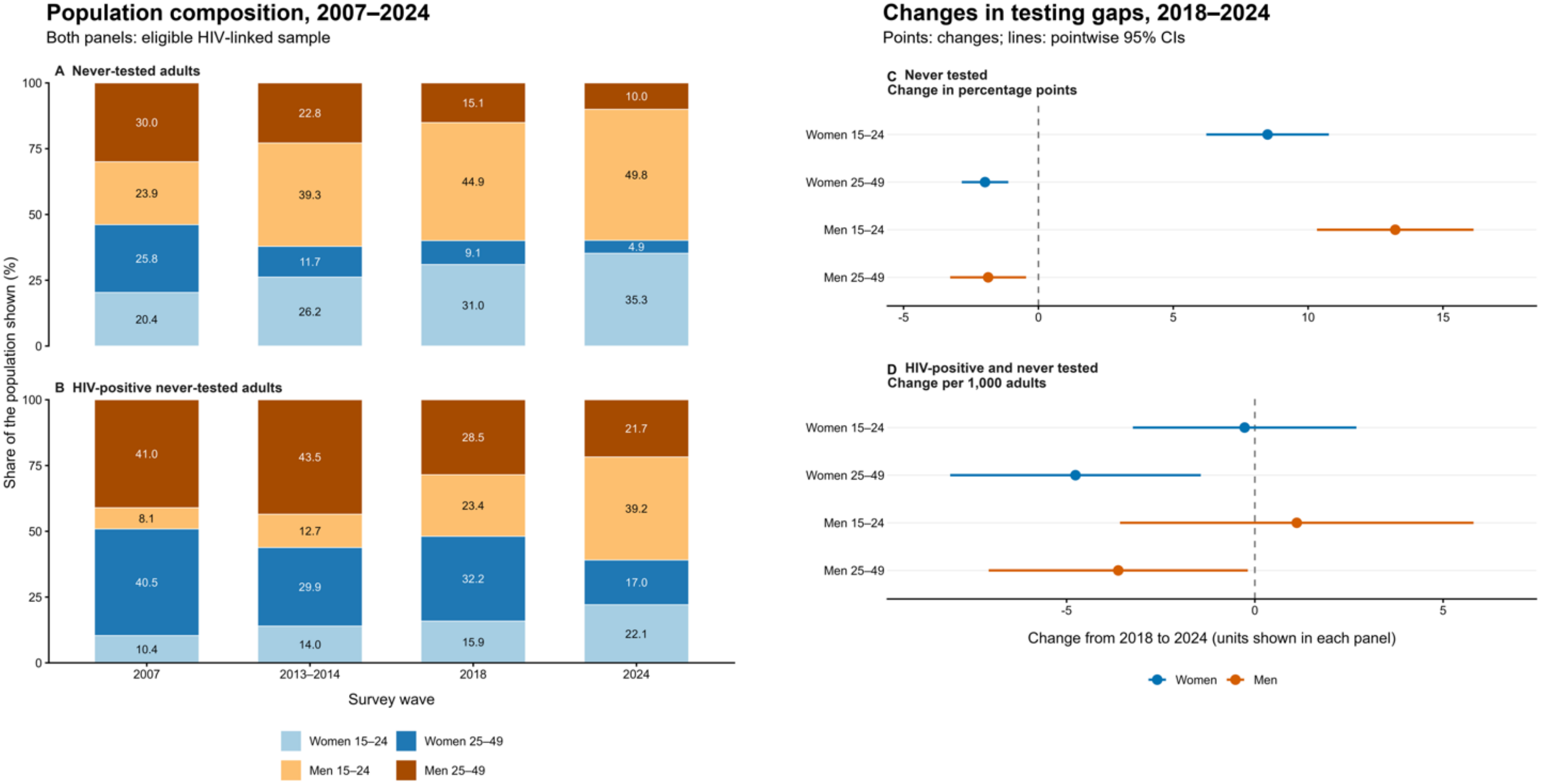
Age–sex composition of never-tested populations and changes in HIV testing gaps, Zambia, 2007–2024. Panels A–B show survey-weighted age–sex shares among never-tested and HIV-positive never-tested adults, respectively, within the eligible HIV-linked sample. Panels C–D show changes from 2018 to 2024 in never-testing (percentage points; full interview sample) and HIV-positive never-testing (per 1,000 adults within each age–sex group; HIV-linked sample), respectively. Changes equal the 2024 estimate minus the 2018 estimate. In panels C–D, points indicate changes, horizontal lines show pointwise 95% confidence intervals, and dashed lines indicate no change. All analyses include adults aged 15–49 years and account for the survey design. Composition shares describe relative representation, not group-specific prevalence or absolute counts. Estimates are not age-standardised, and confidence intervals are not adjusted for multiple comparisons. Historical HIV comparisons are subject to laboratory-method differences; 2013–2014 uses the revised HIV classification.

Joint-outcome estimates among women aged 25–49 years decreased from 7.42 to 2.66 per 1,000: a change of −4.76 (95% CI −8.09 to −1.44; Holm-adjusted p = 0.020). Among men aged 25–49 years, the change was −3.63 per 1,000 (−7.07 to −0.19; adjusted p = 0.117). Changes among women and men aged 15–24 years were −0.27 (−3.24 to 2.70) and +1.11 (−3.58 to 5.81), respectively. Only the change among older women remained statistically significant after Holm adjustment; CIs were pointwise (Figures 2B and 3D; Supplementary Tables S2 and S4).

### Age–sex composition of never-tested populations

Within the HIV-linked sample, young women’s share of never-tested respondents increased from 20.4% in 2007 to 35.3% in 2024, while young men’s share increased from 23.9% to 49.8%. Together, adults aged 15–24 years accounted for approximately 85.1% of never-tested respondents in 2024 (Figure 3A; Supplementary Table S5).

Among HIV-positive never-tested respondents, the shares contributed by women and men aged 25–49 years decreased from 40.5% and 41.0% in 2007 to 17.0% and 21.7% in 2024. Between 2018 and 2024, young men’s share increased from 23.4% to 39.2%, becoming the largest estimated subgroup, while young women’s share increased from 15.9% to 22.1% (Figure 3B; Supplementary Table S5). These shares describe composition, not group-specific prevalence or absolute counts.

### Sensitivity analyses

Age-standardised never-testing increased between 2018 and 2024 from 13.31% to 15.03% among women and from 22.39% to 26.83% among men (Supplementary Table S6). Standardised joint-outcome estimates were close to unstandardised estimates, decreasing from 7.25 to 4.84 per 1,000 using five-year age bands and from 7.17 to 4.88 using broader bands (Supplementary Table S7).

The 2013–2014 joint-outcome estimate differed by classification: 14.09 per 1,000 (95% CI 12.27–16.16) using revised results versus 19.54 (17.19–22.21) using original results (Supplementary Table S8). Including indeterminate or inconclusive results in the denominator while retaining the observed numerator produced small changes, including 14.09 to 13.80 in 2013–2014 and 4.92 to 4.86 in 2024 (Supplementary Table S9). Alternative 2024 strata left the point estimate unchanged, with negligible differences in confidence limits (Supplementary Table S10).

## Discussion

Four national surveys revealed divergent patterns in Zambia’s HIV testing gaps. Never-testing decreased between 2007 and 2018 but increased among adults aged 15–24 years between 2018 and 2024, while declining among those aged 25–49 years. Joint HIV-positive never-tested estimates were lower in successive surveys, although laboratory differences constrain historical comparisons. Younger adults also accounted for larger shares of both never-tested populations. These findings distinguish three complementary measures: lifetime testing coverage, HIV-positive never-testing and population composition.

Earlier ZDHS analyses documented increases in testing and receipt of results in the preceding year among young people between 2007 and 2018 [6]. Regional modelling also estimated improvements in status awareness and shorter intervals between infection and diagnosis [3]. Although these indicators differ from lifetime testing history, our findings suggest that earlier improvements in testing coverage did not continue at a uniform pace. National increases in never-testing persisted after age standardisation, suggesting that changes in the measured age distribution alone did not explain the pattern. However, successive surveys sampled different respondents: increasing never-testing may reflect differences between cohorts entering and leaving age groups, rather than individual changes. Younger adults have had fewer testing opportunities over their lifetimes, and never-testing alone does not establish current clinical need.

Evidence from regional reviews and qualitative studies helps contextualise persistent testing gaps among younger people. Chikwari and colleagues identified individual, health-system and legal barriers to adolescent HIV testing across sub-Saharan Africa, including stigma from providers and communities [17]. In Lusaka, Nyirenda and colleagues described stigma, concerns about confidentiality, dissatisfaction with counselling and practical barriers to accessing testing among adolescent boys and young men [18]. Research among adolescents in Zambia and Kenya similarly identified fear of a positive diagnosis and its perceived consequences as influences on testing decisions [19]. Together, these findings suggest that service availability alone may be insufficient unless services also address young people’s concerns about privacy, social consequences and living with HIV. However, these studies identify plausible barriers rather than establish explanations for the increase observed between 2018 and 2024. Our analysis did not measure changes in these mechanisms.

Changes in service delivery provide additional context but do not establish the causes of the observed increase. An analysis of Zambia’s programme data documented lower HIV testing volumes in 2020 than in 2019, alongside shifts towards targeted testing and service adaptations during the COVID-19 pandemic. However, declines in testing volumes had begun before the pandemic [20]. Programme testing volumes and population-level lifetime testing coverage measure different aspects of service use and cannot be interpreted interchangeably. Our surveys cannot distinguish the contributions of service changes from cohort replacement, changing demand or other influences. The six-year interval between the most recent surveys also prevents identification of when the increase occurred or whether it was sustained throughout that period. These findings support further investigation of testing opportunities and barriers among younger adults rather than attribution to a single policy or event.

HIV-positive never-testing reflects both HIV prevalence and testing history among people living with HIV; it can decline while never-testing increases in the wider population. Improvements in viral suppression between 2016 and 2021 demonstrate broader progress in Zambia’s response [5], but do not directly explain our joint-outcome findings. We cannot separate contributions from previous testing, HIV acquisition, survival or demographic change.

The age–sex composition findings provide information beyond national averages. By 2024, adults aged 15–24 years accounted for approximately 85.1% of never-tested respondents within the HIV-linked sample. Young men accounted for 39.2% of HIV-positive never-tested respondents, compared with 23.4% in 2018. However, their increasing share does not establish an increase in absolute numbers or group-specific prevalence. The estimated change in joint prevalence among young men was imprecise, and their larger share may partly reflect declines in other groups. Older adults also remained disproportionately represented among HIV-positive never-tested respondents relative to all never-tested respondents. Group-specific prevalence and population composition therefore provide complementary information for interpreting testing gaps and informing programme planning.

These findings support differentiated services considering age, sex, exposure risk and preferences, consistent with WHO guidance [1]. In Lusaka, the Yathu-Yathu trial found that community-based, peer-led services increased knowledge of HIV status among young people (73.3% versus 48.4%; adjusted prevalence ratio 1.53, 95% CI 1.36–1.72) [21]. Its definition— self-reported HIV-positive status or testing within 12 months—differs from lifetime testing, and effectiveness beyond the trial’s urban settings requires evaluation. Adding self-testing to door-to-door services improved status knowledge in PopART communities, including among men [8], whereas another Zambian trial found no conclusive increase in recent testing following community kit distribution [22]. Although the interventions and outcomes differed, these findings highlight the importance of how self-testing is delivered and whom it reaches. Qualitative research examining four distribution models in Zambia identified stock availability, distributor support, integration with existing services and adaptations to local delivery conditions as influences on implementation [23]. Together, this evidence supports evaluating reach and service quality rather than assuming that distributing more kits will necessarily close population-level testing gaps. Programmes should assess uptake among previously untested individuals, confirmatory testing after reactive self-tests, and linkage to prevention or treatment services. Our findings identify populations requiring attention but do not establish the most effective or cost-effective delivery strategy.

The study has several strengths. It draws on four nationally representative surveys spanning 17 years, applies a common analytical age range across sexes and survey waves, and accounts for sampling weights, clustering and stratification. Using the full eligible interview sample for never-testing estimates avoids restricting these analyses to respondents with available HIV biomarker results, while linked biomarker data permit examination of HIV-positive never-testing. Analyses of prevalence, within-group changes and age–sex composition provide complementary perspectives on testing gaps. Direct standardisation and sensitivity analyses assess the robustness of findings to age composition, HIV classification, denominator inclusion and survey-strata specification. Comparisons of included and excluded respondents also help characterise potential selection into the HIV-linked sample.

Several limitations require consideration. Testing history is susceptible to recall error and nondisclosure [9]. HIV-positive never-testing excludes previously tested people who subsequently acquired HIV and may include those who concealed earlier testing; it therefore does not capture all undiagnosed infections. Laboratory differences constrain historical comparisons, particularly given the sensitivity of 2013–2014 estimates to classification. Robustness to other analytical choices does not resolve this limitation.

Excluding respondents without definitive HIV results may introduce selection bias. A selection-model analysis of the 2007 ZDHS suggested an association between HIV status and biomarker participation among men, but its assumption-dependent findings do not establish bias in our joint outcome [24]. Despite improved retention—from 79.3% to 96.1%—and included–excluded comparisons (Supplementary Table S11), unobserved differences remain possible. Repeated cross-sectional data cannot establish individual trajectories or causal effects, and small event counts limited subgroup precision. Recent comparisons were exploratory; Holm-adjusted p-values accompanied pointwise CIs. Differences in significance between groups do not demonstrate differences in changes. Standardisation also treated estimated reference weights as fixed.

## Conclusion

In Zambia, estimated never-testing declined between 2007 and 2018, followed by increases among younger adults and declines among older adults between 2018 and 2024. Estimates of HIV-positive never-testing declined across successive surveys, although differences in laboratory methods limit historical comparability. These outcomes warrant separate monitoring, as improvement in one does not necessarily reflect improvement in the other. Testing strategies should address persistent gaps among younger adults while maintaining accessible services for older adults and strengthening linkage to prevention and treatment.

## Data Availability

The individual-level data analysed in this study were obtained from The Demographic and Health Surveys (DHS) Program following authorisation. The datasets are available to researchers upon registration and approval of a data access request at https://dhsprogram.com/data/. All summary results generated in this study are presented in the manuscript and supplementary materials.

## Ethical approval

This study involved a secondary analysis of de-identified data from the Zambia Demographic and Health Surveys conducted between 2007 and 2024. The original surveys were conducted following ethical approval from the relevant institutional ethics committees and informed consent procedures. Permission to access and analyse the datasets was obtained from The DHS Program. No direct participant contact or collection of identifiable information was involved in the present study.

## Data availability

The individual-level data analysed in this study were obtained from The DHS Program following authorisation. Access to the Zambia Demographic and Health Survey datasets is subject to The DHS Program’s registration, approval and data-use conditions. Researchers should request access directly through The DHS Program at https://dhsprogram.com/data/.

## Acknowledgements

The authors acknowledge The DHS Program, the Zambia Statistics Agency, and the participants of the Zambia Demographic and Health Surveys for making this research possible.

## Author contributions

Chibuzor Precious Emmanuel: Conceptualisation, methodology, data curation, formal analysis, visualisation, writing – original draft, and writing – review and editing.

Egbeadumah Emmanuel: Methodology, validation, interpretation of findings, and writing – review and editing.

Both authors read and approved the final manuscript.

