## Supplementary material for "Changing patterns of HIV testing gaps and HIV-positive never-tested populations in Zambia, 2007–2024": Supplentary Tables


### Supplementary Tables S1–S12

**Table S1. Never-testing by age and sex, Zambia, 2007–2024**

| Wave | Age–sex group | Sample N | Events n | Never tested, % (95% CI) |
| --- | --- | --- | --- | --- |
| 2007 | Women 15–24 | 2,998 | 1,926 | 66.1 (63.6, 68.4) |
| 2007 | Women 25–49 | 4,118 | 2,284 | 56.4 (54.1, 58.7) |
| 2007 | Men 15–24 | 2,456 | 2,055 | 84.4 (82.4, 86.2) |
| 2007 | Men 25–49 | 3,517 | 2,542 | 73.5 (71.7, 75.2) |
| 2013–2014 | Women 15–24 | 6,717 | 2,183 | 33.0 (31.4, 34.7) |
| 2013–2014 | Women 25–49 | 9,648 | 1,007 | 10.4 (9.5, 11.4) |
| 2013–2014 | Men 15–24 | 5,650 | 2,990 | 54.3 (52.6, 56.0) |
| 2013–2014 | Men 25–49 | 7,880 | 1,753 | 23.4 (22.0, 24.8) |
| 2018 | Women 15–24 | 5,799 | 1,446 | 24.0 (22.4, 25.6) |
| 2018 | Women 25–49 | 7,884 | 448 | 5.3 (4.6, 6.1) |
| 2018 | Men 15–24 | 4,846 | 1,950 | 38.5 (36.1, 40.9) |
| 2018 | Men 25–49 | 6,258 | 676 | 10.2 (9.2, 11.4) |
| 2024 | Women 15–24 | 5,889 | 1,878 | 32.5 (30.9, 34.1) |
| 2024 | Women 25–49 | 8,062 | 289 | 3.3 (2.9, 3.8) |
| 2024 | Men 15–24 | 5,211 | 2,740 | 51.7 (50.1, 53.3) |
| 2024 | Men 25–49 | 6,217 | 528 | 8.4 (7.6, 9.3) |

Notes: Sample N and events n are unweighted counts. Events are respondents reporting never having tested for HIV. Estimates use the full eligible interview sample with known testing histories and sex-specific interview weights. Confidence intervals account for survey clustering and stratification and are pointwise. Estimates are not age-standardised within the age groups.

**Table S2. HIV-positive never-testing by age and sex, Zambia, 2007–2024**

| Wave | Age–sex group | Sample N | Events n | Joint outcome per 1,000 (95% CI) |
| --- | --- | --- | --- | --- |
| 2007 | Women 15–24 | 2,366 | 101 | 39.72 (31.46, 50.04) |
| 2007 | Women 25–49 | 3,322 | 343 | 105.92 (94.64, 118.37) |
| 2007 | Men 15–24 | 1,929 | 59 | 34.00 (25.50, 45.20) |
| 2007 | Men 25–49 | 2,810 | 338 | 120.26 (106.47, 135.56) |
| 2013–2014 | Women 15–24 | 6,282 | 57 | 9.06 (6.59, 12.45) |
| 2013–2014 | Women 25–49 | 8,891 | 114 | 13.41 (10.68, 16.82) |
| 2013–2014 | Men 15–24 | 5,080 | 42 | 9.02 (6.18, 13.15) |
| 2013–2014 | Men 25–49 | 7,005 | 144 | 22.59 (18.40, 27.72) |
| 2018 | Women 15–24 | 5,564 | 28 | 5.01 (3.17, 7.93) |
| 2018 | Women 25–49 | 7,495 | 46 | 7.42 (4.88, 11.27) |
| 2018 | Men 15–24 | 4,636 | 29 | 8.36 (5.71, 12.23) |
| 2018 | Men 25–49 | 5,881 | 38 | 7.87 (5.42, 11.42) |
| 2024 | Women 15–24 | 5,720 | 27 | 4.74 (3.19, 7.05) |
| 2024 | Women 25–49 | 7,724 | 21 | 2.66 (1.69, 4.17) |
| 2024 | Men 15–24 | 4,997 | 43 | 9.47 (6.58, 13.63) |
| 2024 | Men 25–49 | 5,953 | 23 | 4.24 (2.78, 6.48) |

Notes: Sample N and events n are unweighted counts. Events are respondents with a positive HIV result who reported never having tested for HIV. Estimates use the eligible linked sample with definitive HIV results, known testing histories, and HIV weights. The denominator is all eligible adults within each age–sex group in that sample, not only HIV-positive adults. Confidence intervals account for survey clustering and stratification and are pointwise. Estimates are not age-standardised within the age groups. Historical comparisons are affected by laboratory-method differences; 2013–2014 uses the revised HIV classification.

**Table S3. Changes in never-testing by age and sex, 2018–2024**

| Age–sex group | 2018 (%) | 2024 (%) | Change (95% CI) | Holm-adjusted p |
| --- | --- | --- | --- | --- |
| Women 15–24 | 23.98 | 32.48 | +8.50 (+6.23, +10.77) | <0.001 |
| Women 25–49 | 5.30 | 3.32 | -1.98 (-2.84, -1.12) | <0.001 |
| Men 15–24 | 38.48 | 51.71 | +13.23 (+10.33, +16.13) | <0.001 |
| Men 25–49 | 10.25 | 8.38 | -1.86 (-3.27, -0.46) | 0.009 |

Notes: Changes are expressed in percentage points. Estimates use the full eligible interview sample with known testing histories and sex-specific interview weights. Change equals the 2024 estimate minus the 2018 estimate. Positive values indicate increases and negative values decreases. Changes use full-precision survey-weighted estimates. Variance calculations treat the survey waves as independent; confidence intervals and two-sided tests use an approximate t distribution with Welch–Satterthwaite degrees of freedom. P-values are Holm-adjusted across the four age–sex tests within each outcome, not across the entire study. The 95% confidence intervals are pointwise and are not multiplicity-adjusted; they may therefore lead to different threshold decisions from the adjusted p-values. These are exploratory comparisons informed by the descriptive analyses. Estimates are not age-standardised within the broad groups. Tests assess change within each group, not differences in changes between groups.

**Table S4. Changes in HIV-positive never-testing by age and sex, 2018–2024**

| Age–sex group | 2018 (per 1,000) | 2024 (per 1,000) | Change (95% CI) | Holm-adjusted p |
|---|---|---|---|---|
| Women 15–24 | 5.01 | 4.74 | -0.27 (-3.24, +2.70) | 1.000 |
| Women 25–49 | 7.42 | 2.66 | -4.76 (-8.09, -1.44) | 0.020 |
| Men 15–24 | 8.36 | 9.47 | +1.11 (-3.58, +5.81) | 1.000 |
| Men 25–49 | 7.87 | 4.24 | -3.63 (-7.07, -0.19) | 0.117 |

Notes: Changes are expressed per 1,000 adults in each age–sex group. Estimates use the eligible linked sample with definitive HIV results, known testing histories, and HIV weights. Some groups have relatively few joint events; interpret the interval widths alongside the point estimates. Change equals the 2024 estimate minus the 2018 estimate. Positive values indicate increases and negative values decreases. Changes use full-precision survey-weighted estimates. Variance calculations treat the survey waves as independent; confidence intervals and two-sided tests use an approximate t distribution with Welch–Satterthwaite degrees of freedom. P-values are Holm-adjusted across the four age–sex tests within each outcome, not across the entire study. The 95% confidence intervals are pointwise and are not multiplicity-adjusted; they may therefore lead to different threshold decisions from the adjusted p-values. These are exploratory comparisons informed by the descriptive analyses. Estimates are not age-standardised within the broad groups. Tests assess change within each group, not differences in changes between groups.

**Table S5. Age–sex composition of never-tested populations, Zambia, 2007–2024**

| Wave | Age–sex group | Among never tested: % (95% CI) | Among HIV-positive never-tested: % (95% CI) | Difference: percentage points (95% CI) |
| --- | --- | --- | --- | --- |
| 2007 | Women 15–24 | 20.4 (19.2, 21.5) | 10.4 (8.2, 12.6) | -10.0 (-12.1, -7.9) |
| 2007 | Women 25–49 | 25.8 (24.6, 26.9) | 40.5 (37.3, 43.7) | +14.7 (+11.8, +17.7) |
| 2007 | Men 15–24 | 23.9 (22.7, 25.1) | 8.1 (5.9, 10.3) | -15.8 (-18.1, -13.5) |
| 2007 | Men 25–49 | 30.0 (28.8, 31.1) | 41.0 (37.7, 44.4) | +11.1 (+8.0, +14.1) |
| 2013–2014 | Women 15–24 | 26.2 (24.8, 27.6) | 14.0 (9.9, 18.1) | -12.2 (-16.2, -8.2) |
| 2013–2014 | Women 25–49 | 11.7 (10.6, 12.7) | 29.9 (24.2, 35.5) | +18.2 (+12.8, +23.5) |
| 2013–2014 | Men 15–24 | 39.3 (37.8, 40.8) | 12.7 (8.1, 17.3) | -26.6 (-31.1, -22.2) |
| 2013–2014 | Men 25–49 | 22.8 (21.5, 24.1) | 43.5 (37.3, 49.6) | +20.7 (+14.8, +26.5) |
| 2018 | Women 15–24 | 31.0 (29.4, 32.6) | 15.9 (9.9, 21.9) | -15.1 (-21.2, -9.0) |
| 2018 | Women 25–49 | 9.1 (7.9, 10.3) | 32.2 (22.4, 42.0) | +23.1 (+13.8, +32.4) |
| 2018 | Men 15–24 | 44.9 (42.9, 46.8) | 23.4 (15.2, 31.7) | -21.5 (-29.5, -13.4) |
| 2018 | Men 25–49 | 15.1 (13.6, 16.5) | 28.5 (19.0, 37.9) | +13.4 (+4.3, +22.5) |
| 2024 | Women 15–24 | 35.3 (33.6, 36.9) | 22.1 (14.8, 29.4) | -13.2 (-20.6, -5.7) |
| 2024 | Women 25–49 | 4.9 (4.3, 5.5) | 17.0 (9.7, 24.2) | +12.1 (+4.9, +19.3) |
| 2024 | Men 15–24 | 49.8 (48.1, 51.6) | 39.2 (29.1, 49.3) | -10.6 (-21.0, -0.3) |
| 2024 | Men 25–49 | 10.0 (9.0, 11.0) | 21.7 (14.1, 29.4) | +11.7 (+4.1, +19.3) |

Notes: Adults aged 15–49 in the eligible linked HIV-analysis sample with definitive HIV results and known testing histories. Estimates use HIV weights and account for survey design. The first share describes the age–sex distribution among all never-tested adults in this sample; the second describes the distribution among HIV-positive never-tested adults. Each set of four shares sums to 100% within a wave, apart from displayed rounding. The difference equals the second share minus the first. Positive differences indicate a larger share among HIV-positive never-tested adults; negative differences indicate a smaller share. Difference confidence intervals account for covariance between the two share estimates. All confidence intervals are pointwise and are not adjusted for multiple comparisons. These are composition measures, not group-specific HIV prevalence, absolute counts, or changes between waves. Historical HIV comparisons are affected by laboratory-method differences; 2013–2014 uses the revised HIV classification.

**Table S6. Age standardisation of never-testing by sex, Zambia, 2007–2024**

| Wave | Sex | Unstandardised % (95% CI) | Age-standardised % (95% CI) |
| --- | --- | --- | --- |
| 2007 | Women | 60.41 (58.52, 62.27) | 60.60 (58.70, 62.47) |
| 2007 | Men | 77.98 (76.63, 79.28) | 78.33 (76.96, 79.64) |
| 2013–2014 | Women | 19.56 (18.63, 20.52) | 19.80 (18.92, 20.71) |
| 2013–2014 | Men | 36.30 (35.08, 37.54) | 36.54 (35.33, 37.76) |
| 2018 | Women | 13.13 (12.24, 14.07) | 13.31 (12.50, 14.17) |
| 2018 | Men | 22.40 (21.10, 23.76) | 22.39 (21.14, 23.70) |
| 2024 | Women | 15.51 (14.66, 16.40) | 15.03 (14.31, 15.78) |
| 2024 | Men | 27.71 (26.73, 28.72) | 26.83 (25.99, 27.69) |

Notes: Adults aged 15–49 in the full eligible interview sample with known testing histories. Estimates use sex-specific interview weights. Age-standardised estimates use seven five-year age bands and the within-sex age distribution derived from the common internal reference population. Reference weights are treated as fixed. Confidence intervals are pointwise and account for survey clustering and stratification. The two columns use overlapping respondents; they are not independent-sample comparisons.

**Table S7. Age–sex standardisation of HIV-positive never-testing, Zambia, 2007–2024**

| Wave | Unstandardised | Five-year age bands | Broader age bands |
| --- | --- | --- | --- |
| 2007 | 81.81 (74.42, 89.87) | 81.25 (74.20, 88.91) | 81.09 (74.04, 88.75) |
| 2013–2014 | 14.09 (12.27, 16.16) | 13.96 (12.16, 16.01) | 13.97 (12.18, 16.02) |
| 2018 | 7.18 (5.71, 9.02) | 7.25 (5.75, 9.14) | 7.17 (5.68, 9.05) |
| 2024 | 4.92 (3.92, 6.19) | 4.84 (3.85, 6.09) | 4.88 (3.88, 6.14) |

Notes: All entries are estimates per 1,000 adults with pointwise 95% confidence intervals. The denominator is the eligible linked HIV-analysis sample with definitive HIV results, known testing histories and usable HIV weights. Five-year standardisation uses 14 age–sex cells. Broader standardisation uses six cells: women and men aged 15–24, 25–34 and 35–49. Both use the same internal reference distribution, formed by equally averaging the four wave-specific weighted age–sex distributions; broader-cell reference weights aggregate the finer cells. Reference weights are treated as fixed. Some cells contain few joint events. Standardisation does not resolve laboratory-method differences between waves. The 2013–2014 results use the revised HIV classification.

**Table S8. HIV-positive never-testing under alternative HIV classifications, Zambia, 2013–2014**

| Classification | Sample N | Joint outcome per 1,000 (95% CI) |
| --- | --- | --- |
| Confirmed classification | 27,258 | 14.09 (12.27, 16.16) |
| Original classification | 27,838 | 19.54 (17.19, 22.21) |

Notes: Sample N is unweighted. The source label 'Confirmed classification' identifies the revised classification used in the principal analysis. The original classification is a sensitivity analysis. Each specification requires definitive HIV results, known testing history, and usable HIV weights; classification changes can therefore alter both the numerator and the included sample. Intervals are pointwise and account for survey design. These estimates describe the joint outcome only; they do not establish robustness of every composition contrast or trend test.

**Table S9. Sensitivity to inclusion of unresolved HIV results, Zambia, 2007–2024**

| Wave | Denominator | Sample N | Observed joint outcome per 1,000 (95% CI) |
| --- | --- | --- | --- |
| 2007 | Definitive results only | 10,427 | 81.81 (74.42, 89.87) |
| 2007 | Including unresolved results | 10,429 | 81.79 (74.40, 89.84) |
| 2013–2014 | Definitive results only | 27,258 | 14.09 (12.27, 16.16) |
| 2013–2014 | Including unresolved results | 27,831 | 13.80 (12.02, 15.83) |
| 2018 | Definitive results only | 23,576 | 7.18 (5.71, 9.02) |
| 2018 | Including unresolved results | 23,724 | 7.13 (5.68, 8.96) |
| 2024 | Definitive results only | 24,394 | 4.92 (3.92, 6.19) |
| 2024 | Including unresolved results | 24,717 | 4.86 (3.87, 6.11) |

Notes: Sample N is unweighted. The broader denominator adds respondents with indeterminate or inconclusive HIV results while retaining the same observed positive-result-and-never-tested numerator. Unresolved results are not classified as confirmed negative. Consequently, the broader estimate concerns the observed positive-result outcome in an expanded denominator; it does not estimate the unknown true HIV status of respondents with unresolved results. Both specifications require known testing history and usable HIV weights. Intervals are pointwise and account for survey design. The specifications overlap in respondents.

**Table S10. Sensitivity of HIV-positive never-testing to survey strata, Zambia, 2024**

| Strata specification | Joint outcome per 1,000 (95% CI) | Standard error |
| --- | --- | --- |
| Principal: v022 | 4.9236 (3.9168, 6.1875) | 0.5730 |
| Alternative: v023 | 4.9236 (3.9168, 6.1876) | 0.5730 |

Notes: The principal specification uses v022; the alternative uses v023. Both use the same eligible linked respondents, outcomes and HIV weights. Identical point estimates are therefore expected. Any differences in standard errors and confidence limits reflect the strata used for variance estimation. Four decimal places are displayed solely to show the small numerical differences. This table assesses the national joint outcome; it does not validate every subgroup contrast. Intervals are pointwise.

**Table S11. Characteristics of respondents included in and excluded from the HIV-linked analysis**
Panel A: Zambia, 2007

| Characteristic | Category | Women<br>Included<br>N = 5,688 | Women<br>Excluded<br>N = 1,458 | Men<br>Included<br>N = 4,739 | Men<br>Excluded<br>N = 1,266 |
| --- | --- | --- | --- | --- | --- |
| Age group | 15–24 years | 2,366 (40.5) | 637 (43.8) | 1,929 (40.8) | 548 (43.5) |
| | 25–49 years | 3,322 (59.5) | 821 (56.2) | 2,810 (59.2) | 718 (56.5) |
| Residence | Urban | 2,528 (41.2) | 650 (45.5) | 2,028 (41.4) | 603 (50.2) |
| | Rural | 3,160 (58.8) | 808 (54.5) | 2,711 (58.6) | 663 (49.8) |
| Education | No education | 573 (10.2) | 168 (11.0) | 201 (4.3) | 62 (4.9) |
| | Primary | 2,978 (53.6) | 827 (57.7) | 2,157 (46.3) | 602 (46.3) |
| | Secondary | 1,854 (31.0) | 388 (26.0) | 2,053 (42.3) | 509 (40.6) |
| | Higher | 283 (5.2) | 75 (5.3) | 328 (7.1) | 93 (8.2) |
| Wealth quintile | Poorest | 896 (17.6) | 235 (16.3) | 850 (19.4) | 201 (15.7) |
| | Poorer | 984 (18.1) | 261 (17.3) | 689 (14.9) | 181 (13.2) |
| | Middle | 1,115 (17.8) | 294 (18.3) | 955 (18.4) | 259 (17.9) |
| | Richer | 1,381 (21.5) | 352 (23.6) | 1,187 (22.4) | 316 (25.2) |
| | Richest | 1,312 (25.0) | 316 (24.5) | 1,058 (24.9) | 309 (28.0) |
| Testing history | Never tested | 3,339 (60.0) | 871 (60.7) | 3,632 (77.9) | 965 (76.1) |
| | Ever tested | 2,349 (40.0) | 557 (37.5) | 1,107 (22.1) | 269 (21.1) |
| | Unknown | 0 (0.0) | 30 (1.8) | 0 (0.0) | 32 (2.7) |

Notes: Adults aged 15–49 meeting the study's interview, household-linkage and overnight-residence criteria. Cells show unweighted n (interview-weighted %); column Ns are unweighted. Percentages describe composition within each sex and inclusion group and sum to 100% within each characteristic, apart from rounding. Included respondents have definitive HIV results, known testing histories, and usable HIV weights; excluded respondents fail at least one of these requirements. Both groups are described using sex-specific interview weights, not HIV weights. Missing education and unknown testing history remain in the denominators and are shown when present. Wealth quintiles represent relative wealth within each survey. Comparisons are descriptive; no confidence intervals or hypothesis tests are presented. These comparisons do not assess nonresponse among people who were not interviewed.

### Table S11 (continued). Characteristics of respondents included in and excluded from the HIV-linked analysis

Panel B: Zambia, 2013–2014

| Characteristic | Category | Women Included N = 15,173 | Women Excluded N = 1,238 | Men Included N = 12,085 | Men Excluded N = 1,445 |
| --- | --- | --- | --- | --- | --- |
| Age group | 15–24 years | 6,282 (40.9) | 444 (35.0) | 5,080 (42.1) | 570 (39.7) |
| | 25–49 years | 8,891 (59.1) | 794 (65.0) | 7,005 (57.9) | 875 (60.3) |
| Residence | Urban | 7,167 (45.3) | 704 (57.0) | 5,479 (44.8) | 858 (61.6) |
| | Rural | 8,006 (54.7) | 534 (43.0) | 6,606 (55.2) | 587 (38.4) |
| Education | No education | 1,240 (8.3) | 120 (9.6) | 428 (3.6) | 64 (4.7) |
| | Primary | 7,174 (47.5) | 477 (38.1) | 4,911 (40.3) | 460 (33.2) |
| | Secondary | 6,017 (39.3) | 526 (43.9) | 5,871 (48.8) | 730 (49.8) |
| | Higher | 733 (4.8) | 114 (8.4) | 868 (7.2) | 190 (12.4) |
| | Missing | 9 (<0.1) | 1 (<0.1) | 7 (<0.1) | 1 (<0.1) |
| Wealth quintile | Poorest | 2,646 (17.6) | 192 (15.2) | 1,934 (15.6) | 168 (10.7) |
| | Poorer | 2,822 (17.8) | 178 (13.3) | 2,408 (18.8) | 198 (12.3) |
| | Middle | 3,271 (19.1) | 220 (14.6) | 2,592 (19.2) | 242 (15.6) |
| | Richer | 3,198 (21.5) | 244 (20.1) | 2,634 (22.9) | 353 (24.2) |
| | Richest | 3,236 (24.0) | 404 (36.8) | 2,517 (23.6) | 484 (37.1) |
| Testing history | Never tested | 2,938 (19.4) | 252 (21.0) | 4,223 (36.0) | 520 (38.4) |
| | Ever tested | 12,235 (80.6) | 940 (75.7) | 7,862 (64.0) | 925 (61.6) |
| | Unknown | 0 (0.0) | 46 (3.3) | 0 (0.0) | 0 (0.0) |

Notes: Adults aged 15–49 meeting the study's interview, household-linkage and overnight-residence criteria. Cells show unweighted n (interview-weighted %); column Ns are unweighted. Percentages describe composition within each sex and inclusion group and sum to 100% within each characteristic, apart from rounding. Included respondents have definitive HIV results, known testing histories, and usable HIV weights; excluded respondents fail at least one of these requirements. Both groups are described using sex-specific interview weights, not HIV weights. Missing education and unknown testing history remain in the denominators and are shown when present. Wealth quintiles represent relative wealth within each survey. Comparisons are descriptive; no confidence intervals or hypothesis tests are presented. These comparisons do not assess nonresponse among people who were not interviewed.

**Table S11 (continued). Characteristics of respondents included in and excluded from the HIV-linked analysis**

Panel C: Zambia, 2018

| Characteristic | Category | Women Included N = 13,059 | Women Excluded N = 624 | Men Included N = 10,517 | Men Excluded N = 587 |
| --- | --- | --- | --- | --- | --- |
| Age group | 15–24 years | 5,564 (42.2) | 235 (36.1) | 4,636 (43.6) | 210 (34.4) |
| | 25–49 years | 7,495 (57.8) | 389 (63.9) | 5,881 (56.4) | 377 (65.6) |
| Residence | Urban | 5,192 (46.1) | 321 (57.3) | 3,885 (44.0) | 306 (59.1) |
| | Rural | 7,867 (53.9) | 303 (42.7) | 6,632 (56.0) | 281 (40.9) |
| Education | No education | 1,080 (7.6) | 65 (9.8) | 416 (3.9) | 34 (5.6) |
| | Primary | 5,990 (44.7) | 227 (35.7) | 4,216 (38.1) | 183 (29.8) |
| | Secondary | 5,293 (42.4) | 263 (45.6) | 5,094 (50.1) | 293 (53.4) |
| | Higher | 696 (5.4) | 69 (9.0) | 791 (7.9) | 77 (11.2) |
| Wealth quintile | Poorest | 2,720 (17.9) | 124 (17.1) | 2,030 (16.5) | 103 (13.3) |
| | Poorer | 2,591 (17.7) | 86 (12.9) | 2,124 (17.6) | 90 (14.7) |
| | Middle | 2,589 (18.3) | 94 (13.9) | 2,294 (20.1) | 97 (15.6) |
| | Richer | 2,454 (22.2) | 105 (17.1) | 1,977 (22.7) | 113 (25.2) |
| | Richest | 2,705 (23.9) | 215 (39.0) | 2,092 (23.1) | 184 (31.3) |
| Testing history | Never tested | 1,769 (12.8) | 125 (19.2) | 2,490 (22.5) | 136 (21.2) |
| | Ever tested | 11,290 (87.2) | 499 (80.8) | 8,027 (77.5) | 451 (78.8) |

Notes: Adults aged 15–49 meeting the study's interview, household-linkage and overnight-residence criteria. Cells show unweighted n (interview-weighted %); column Ns are unweighted. Percentages describe composition within each sex and inclusion group and sum to 100% within each characteristic, apart from rounding. Included respondents have definitive HIV results, known testing histories, and usable HIV weights; excluded respondents fail at least one of these requirements. Both groups are described using sex-specific interview weights, not HIV weights. Missing education and unknown testing history remain in the denominators and are shown when present. Wealth quintiles represent relative wealth within each survey. Comparisons are descriptive; no confidence intervals or hypothesis tests are presented. These comparisons do not assess nonresponse among people who were not interviewed.

**Table S11 (continued). Characteristics of respondents included in and excluded from the HIV-linked analysis**

Panel D: Zambia, 2024

| Characteristic | Category | Women<br>Included<br>N = 13,444 | Women<br>Excluded<br>N = 507 | Men<br>Included<br>N = 10,950 | Men<br>Excluded<br>N = 478 |
| --- | --- | --- | --- | --- | --- |
| Age group | 15–24 years | 5,720 (42.2) | 169 (32.0) | 4,997 (44.7) | 214 (43.2) |
| | 25–49 years | 7,724 (57.8) | 338 (68.0) | 5,953 (55.3) | 264 (56.8) |
| Residence | Urban | 5,936 (51.0) | 195 (46.2) | 4,269 (46.4) | 196 (49.2) |
| | Rural | 7,508 (49.0) | 312 (53.8) | 6,681 (53.6) | 282 (50.8) |
| Education | No education | 918 (6.5) | 41 (7.7) | 479 (4.1) | 22 (3.9) |
| | Primary | 5,645 (39.4) | 204 (37.1) | 4,355 (37.1) | 169 (32.7) |
| | Secondary | 5,974 (46.6) | 215 (43.6) | 5,285 (50.0) | 232 (49.3) |
| | Higher | 907 (7.6) | 47 (11.6) | 831 (8.8) | 55 (14.1) |
| Wealth quintile | Poorest | 2,715 (17.4) | 110 (18.3) | 2,300 (18.1) | 93 (15.4) |
| | Poorer | 2,657 (17.2) | 99 (16.7) | 2,390 (19.2) | 95 (17.8) |
| | Middle | 2,741 (19.1) | 98 (18.6) | 2,349 (20.1) | 95 (19.1) |
| | Richer | 2,674 (22.3) | 105 (23.1) | 2,007 (21.3) | 95 (22.0) |
| | Richest | 2,657 (23.9) | 95 (23.3) | 1,904 (21.4) | 100 (25.7) |
| Testing history | Never tested | 2,101 (15.6) | 66 (11.9) | 3,141 (27.8) | 127 (26.5) |
| | Ever tested | 11,343 (84.4) | 441 (88.1) | 7,809 (72.2) | 351 (73.5) |

Notes: Adults aged 15–49 meeting the study's interview, household-linkage and overnight-residence criteria. Cells show unweighted n (interview-weighted %); column Ns are unweighted. Percentages describe composition within each sex and inclusion group and sum to 100% within each characteristic, apart from rounding. Included respondents have definitive HIV results, known testing histories, and usable HIV weights; excluded respondents fail at least one of these requirements. Both groups are described using sex-specific interview weights, not HIV weights. Missing education and unknown testing history remain in the denominators and are shown when present. Wealth quintiles represent relative wealth within each survey. Comparisons are descriptive; no confidence intervals or hypothesis tests are presented. These comparisons do not assess nonresponse among people who were not interviewed.

**Table S12. Dataset coding and analytical definitions, Zambia DHS, 2007–2024**

| Characteristic | 2007 | 2013–2014 | 2018 | 2024 |
| --- | --- | --- | --- | --- |
| Analytical age range | Women and men aged 15–49 | Women and men aged 15–49 | Women and men aged 15–49 | Women and men aged 15–49 |
| Ever-tested variable: women/men | v781 / mv781 | v781 / mv781 | v781 / mv781 | v781 / mv781 |
| Never-tested definition | Ever-tested variable = 0 | Ever-tested variable = 0 | Ever-tested variable = 0 | Ever-tested variable = 0 |
| Ever-tested definition | Ever-tested variable = 1 | Ever-tested variable = 1 | Ever-tested variable = 1 | Ever-tested variable = 1 |
| Unknown testing history | Missing or nonbinary responses excluded from testing-history analyses | Missing or nonbinary responses excluded from testing-history analyses | Missing or nonbinary responses excluded from testing-history analyses | Missing or nonbinary responses excluded from testing-history analyses |
| Receipt of previous test results | v828 / mv828; not required to define ever-testing | v828 / mv828; not required to define ever-testing | v828 / mv828; not required to define ever-testing | v828 / mv828; not required to define ever-testing |
| Principal HIV-result variable | hiv03 | shiv51 (revised) | hiv03 | hiv03 |
| HIV-positive codes | 1, 2 or 3 | 1 | 1, 2 or 3 | 1, 2 or 3 |
| HIV-negative code | 0 | 0 | 0 | 0 |
| Other HIV results | Not classified as negative; excluded from the principal definitive-result sample | Not classified as negative; excluded from the principal definitive-result sample | Not classified as negative; excluded from the principal definitive-result sample | Not classified as negative; excluded from the principal definitive-result sample |
| Full-interview analysis weights | v005 / mv005, applied separately by sex | v005 / mv005, applied separately by sex | v005 / mv005, applied separately by sex | v005 / mv005, applied separately by sex |
| HIV-linked analysis weight | hiv05 | hiv05 | hiv05 | hiv05 |
| Joint-outcome denominator | Eligible adults with definitive HIV results, known testing history and usable HIV weights | Eligible adults with definitive HIV results, known testing history and usable HIV weights | Eligible adults with definitive HIV results, known testing history and usable HIV weights | Eligible adults with definitive HIV results, known testing history and usable HIV weights |
| Classification sensitivity analysis | Not applicable | Original hiv03 compared with revised shiv51 | Not applicable | Not applicable |

Notes: Entries describe the study's analytical definitions and variables in the downloaded DHS recode datasets. Codes shown are recode values, not necessarily the response codes printed in the questionnaires. Eligible participants also met the study's completed-interview, household-linkage and overnight-residence criteria. Self-reported never-testing concerns testing before the survey; it is not defined by receipt of a previous test result. For hiv03, positive codes distinguish HIV-1, HIV-2 and dual positivity. The 2013–2014 principal analysis uses the revised shiv51 classification; other waves use hiv03. Missing, indeterminate, inconclusive, and other nondefinitive results are not treated as confirmed HIV-negative. The joint-outcome denominator includes both HIV-positive and HIV-negative adults meeting the analytical requirements. An expanded-denominator sensitivity analysis is reported separately. DHS sampling weights were divided by 1,000,000 before analysis. This table documents dataset coding and analytical rules; it does not establish equivalence of laboratory procedures or questionnaire routing across surveys.
